# Cohort profile: the Porto Alegre Longitudinal Study of Aging and Neurodegenerative Diseases (PORTO-AD), a self-sustained research cohort in memory care, southern Brazil

**DOI:** 10.64898/2026.12.13.26370352

**Authors:** Wyllians Vendramini Borelli, Andrei Bieger, Joana E. Senger, André Luiz Rodrigues Palmeira, Carolina Heck Haubrich, Tatiane Morgana da Silva, Renata Kochhann, Mariana Dagnino, Brunna Jaeger Telló, Eduardo R Zimmer, Pedro Rosa-Neto, Luiz Antonio Nasi, Sheila Cristina Ouriques Martins

## Abstract

**Purpose:** The Porto Alegre Longitudinal Study of Aging and Neurodegenerative Diseases (PORTO-AD) was established to test whether structured, harmonisable, longitudinal research data and biobanking can be generated within routine secondary care for cognitive disorders, without a dedicated research grant.

**Participants:** PORTO-AD is based at the Memory Center of Hospital Moinhos de Vento, a philanthropic, private secondary-care service in Porto Alegre, southern Brazil. All patients aged 18 years or older seen since the service opened in October 2023 are enrolled. As of 28 October 2026, 547 participants had been enrolled (mean age 70.7 years; 66% women; median 16 years of schooling; 95% White ancestry). Assessment is embedded in the clinical pathway and includes cognitive and functional screening (MMSE, MoCA, QDRS and FAQ), vascular risk factors and comorbidities, diagnosis, and additional datasets that comprise a neuropsychological battery (n=176), an imaging repository (MRI n=248; amyloid PET n=130) and a biorepository of blood (n=126) and cerebrospinal fluid (n=12).

**Findings to date:** The cohort is reported at baseline. The syndromic spectrum is mostly mild cognitive impairment and dementia, with a frequent vascular risk profile. As a realised proof of concept, the Brazilian-Portuguese QDRS was validated within the cohort and entered routine screening in April 2026.

**Future plans:** Structured follow-up waves are planned at 3 and 5 years after baseline, conducted by a clinical fellow within routine care. The cohort is open to collaboration and harmonisation; de-identified data and samples are available on request, subject to ethics approval and a transfer agreement.

**Registration:** Research Ethics Committee of Hospital Moinhos de Vento, #6.308.735 (CAAE 73731323.7.0000.5330).

**Strengths and limitations of this study:**

- Consecutive enrolment of every patient referred to a secondary-care memory service removes the volunteer selection of research-clinic cohorts and describes who actually reaches specialist cognitive care in a middle-income country.
- Data collection is embedded in routine care through a structured case-report form based on the NACC Uniform Data Set v3, with adjudicated syndromic, a biorepository of blood and CSF based on the TRIAD cohort, and clinical neuroimaging.
- The cohort is self-sustained, without a dedicated research grant, so the model is replicable in similar secondary-care settings.
- The service is private-pay and single-site, so the sample is highly educated and predominantly of self-reported White ancestry, limiting generalisation to the public system and to admixed, low-education populations.
- Complementary investigations and the Clinical Dementia Rating are obtained on clinical indication, so biomarker and staging data are not missing at random, and no follow-up wave has yet been completed.

## INTRODUCTION

The global burden of Alzheimer’s disease and related dementias (ADRD) is shifting towards low- and middle-income countries (LMICs) [1]. In Latin America, dementia incidence is high [2], under-diagnosis is pervasive [3] and access to prevention and specialist care is limited [4]. Their distinctive profile — admixed ancestry [5], a particular vascular and metabolic risk pattern, and wide variation in schooling and literacy [4,6] — can shift the performance of cognitive instruments and the interpretation of AD biomarker cut-offs [6]. Social and health determinants show population-specific associations with cognitive and functional outcomes across Latin America, with educational attainment particularly relevant to cognition in Brazil [7]. Evidence across 40 countries further links physical, social and sociopolitical exposures to disparities in accelerated ageing, with biobehavioural age gaps predicting subsequent cognitive and functional decline [8]. Yet cohorts characterising these disorders directly in Latin American populations remain scarce [9].

Existing ADRD cohorts have typically been assembled in tertiary or academic centres and enriched with research volunteers, which maximises phenotyping depth but introduces selection that limits generalisability. They have also depended on dedicated project funding, making data collection episodic and research bolted on to care rather than generated by it. Rather than recruiting a research sample alongside a clinic, new cohorts can embed structured, harmonisable data collection within the routine work of specialised brain-health services [10], so that the encounter delivering care also generates research-grade data at little additional cost. Secondary care is well placed: it receives a broad inflow of people with cognitive, behavioural and related complaints, and its research infrastructure is that of clinical care itself [4].

The Porto Alegre Longitudinal Study of Aging and Neurodegenerative diseases (PORTO-AD) is based at the Memory Center of Hospital Moinhos de Vento, a philanthropic secondary-care service in Porto Alegre, southern Brazil. The Center opened in October 2023 and enrolment began with its first consultation, so the cohort comprises its entire caseload. Follow-up is conducted by a clinical fellow, aligning training, care and research in one workflow.

The cohort was set up to answer a question of feasibility and sustainability as much as of epidemiology: whether structured, harmonisable, longitudinal data collection and biobanking can be embedded within routine secondary care in a middle-income country without a dedicated research grant, yielding a resource with the completeness and biomarker coverage needed for downstream research. This Cohort Profile describes PORTO-AD’s design, setting, participants, measures and biorepository and its baseline composition.

## COHORT DESCRIPTION

### Setting and participants

PORTO-AD is set in a secondary-care memory service rather than a tertiary or academic referral centre, a distinction central to its composition. Patients reach the service through self-referral, the private primary-care network and other neurologists. Care is private, fee-for-service; public (SUS) patients are seen only within research projects, so payment modality, more than referral route, determines who enters the cohort.

This real-world cohort includes every eligible patient who attends the Memory Center is enrolled, without a pre-specified research phenotype. This removes the volunteer selection of research-clinic cohorts, though not that inherent in reaching a private specialist service. Eligibility requires an age of 18 years or older and referral for a cognitive, behavioural or related neurological complaint, with no restriction by diagnosis or severity; the single exclusion criterion is a concurrent end-of-life condition. Of the 571 patients assessed in the period, 18 (3.2%) did not sign the informed consent form and were excluded, and six had no baseline screening record; the remaining 547 constitute the cohort described here (figure 1). Of these, 440 (80.4%) signed the broad consent form for research use of their data and samples, and one participant later withdrew consent.

**Figure 1.**
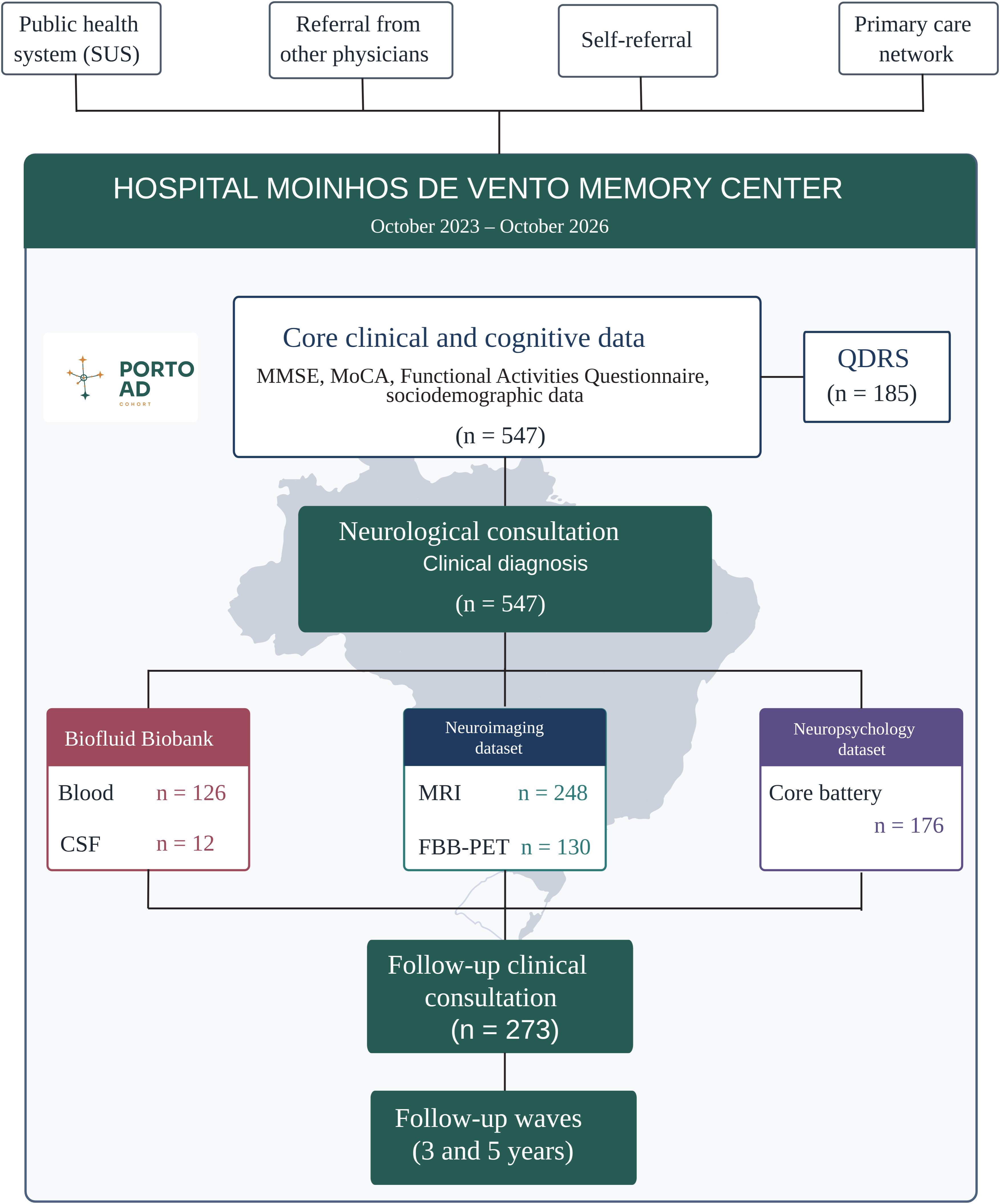
Clinical and research pathway of PORTO-AD from October 2023 to 28 October 2026: sources of referral, the core clinical and cognitive dataset (n = 547; QDRS n = 185), the neurological consultation with adjudicated diagnosis, the additional datasets available at the census (biofluid biorepository, blood n = 126 and CSF n = 12; neuroimaging, MRI n = 248 and FBB-PET n = 130; neuropsychological core battery n = 176), participants with at least one clinical visit after baseline (n = 273) and the planned follow-up waves.

### Follow-up

PORTO-AD is a young cohort, reported at baseline. Because enrolment began in October 2023, the earliest participants reached the first scheduled reassessment window in October 2026, and no follow-up wave had been completed at the census. The longitudinal design is therefore described as planned; retention, attrition and reasons for loss will be reported with the first wave.

Structured reassessment is planned in two waves, at 3 and 5 years after baseline. Participants with a clinical visit within the wave window are reassessed in person with the core battery by a supervised clinical fellow, within the research protocol at no cost; when a reassessment shows decline, an earlier re-evaluation is scheduled on clinical judgement, so follow-up also feeds back into care.

Meanwhile, participants remain in routine specialist care, and clinical contact gives an early indication of engagement: the 547 participants have been seen across 963 clinical encounters (mean 1.76; median 1, range 1–11), and 273 (49.9%) attended at least one return visit (Table 1). These are routine visits rather than research waves and indicate ongoing contact, not protocol-defined retention; longitudinal outcomes such as conversion to dementia await future wave analyses.

**Table 1.** PORTO-AD cohort baseline clinical and cognitive characteristics.

| **Characteristic** | **Value (n = 547)** | **Missing, n (%)** |
|---|---|---|
| **Sociodemographics** |  |  |
| Age, mean years (SD) | 70.7 (11.3) | 0 |
| Female sex, n (%) | 359 (65.6) | 0 |
| Education, median years (IQR) | 16 (11–18) | 0 |
| White self-reported ancestry, n (%) | 389 (94.9) | 137 (25.0) |
| **Clinical presentation** |  |  |
| Syndromic diagnosis, n (%) |  | 0 |
| Mild cognitive impairment | 209 (38.5) |  |
| Dementia, amnestic | 171 (31.5) |  |
| Subjective cognitive decline | 70 (12.9) |  |
| Cognitively Unimpaired (asymptomatic) | 24 (4.4) |  |
| Major depression | 24 (4.4) |  |
| Dementia, non-amnestic | 19 (3.5) |  |
| Other | 30 (5.5) |  |
| Global CDR score, n (%) |  | 253 (46.3) |
| 0 | 64 (21.8) |  |
| 0.5 | 125 (42.5) |  |
| 1 | 69 (23.5) |  |
| 2 | 30 (10.2) |  |
| **Characteristic** | **Value (n = 547)** | **Missing, n (%)** |
| 3 | 6 (2.0) |  |
| **Cognitive & functional measures** |  |  |
| MMSE, mean (SD) | 22.5 (6.3) | 0 |
| MoCA, mean (SD) | 18.6 (7.3) | 2 (0.4) |
| QDRS total, mean (SD)* | 7.2 (5.6) | 362 (66.2) |
| Pfeffer (FAQ) total, mean (SD) | 6.8 (8.2) | 1 (0.2) |
| **Vascular burden & comorbidities** |  |  |
| Hypertension, n (%) | 260 (47.5) | 0 |
| Diabetes, n (%) | 97 (18.0) | 8 (1.5) |
| Hyperlipidaemia, n (%) | 271 (52.3) | 29 (5.3) |
| **Clinical follow-up** |  |  |
| Total encounters | 963 | — |
| Encounters per participant, mean (SD) | 1.76 (1.09) | — |
| Participants with ≥1 clinical visit after baseline, n (%) | 273 (49.9) | — |

*SD, standard deviation; IQR, interquartile range; CDR, Clinical Dementia Rating; QDRS, Quick Dementia Rating System; MMSE, Mini-Mental State Examination; MoCA, Montreal Cognitive Assessment; FAQ, Pfeffer Functional Activities Questionnaire; PET, positron-emission tomography; FDG, fluorodeoxyglucose; CSF, cerebrospinal fluid; MRI, magnetic resonance imaging. Percentages are of non-missing values; \*The QDRS entered routine screening in April 2026 and was completed by 148 of the 152 participants enrolled since.*

### Measures

PORTO-AD assessments are embedded in the clinical pathway in three structured phases — cognitive screening, neurological evaluation and complementary examinations. Core assessments are available for all patients; additional datasets — a neuropsychological battery, an imaging repository and a biofluid biorepository — follow the examinations requested during the workup. These datasets overlap only partly: of the 547 participants, 313 (57.2%) have at least one of neuropsychological assessment, MRI, amyloid PET or CSF, 188 (34.4%) have two or more and 64 (11.7%) have three or more (online supplemental table S1 and figure S1).

### Core clinical and cognitive assessment

In the first phase, trained nursing staff obtain broad informed consent and administer a standardised battery: cognitive screening with the Brazilian MMSE [11] and MoCA [12,13], the Pfeffer Functional Activities Questionnaire (FAQ) [14], and a structured assessment of vascular and metabolic risk. MMSE and MoCA are recorded as raw scores, with years of education recorded separately for education-specific cut-offs. The Brazilian-Portuguese Quick Dementia Rating System (QDRS) [15], validated within the cohort, entered routine screening in April 2026 and was completed by 148 of the 152 participants enrolled since; being informant-based, it did not lengthen assessment. A further 37 earlier participants have a QDRS from its validation study; the remainder lack a baseline QDRS (Table 1).

In the second phase, cognitive and behavioural neurologists establish the syndromic and etiologic diagnosis. Syndromic categories follow published criteria: mild cognitive impairment and dementia (NIA-AA) [16,17], subjective cognitive decline (SCD-I) [18] and major depressive disorder (DSM-5) [19]; dementia is classed as amnestic or non-amnestic (including early-onset). All diagnoses are adjudicated independently by two of the Center’s neurologists, with disagreements settled by consensus. Global severity is rated with the Clinical Dementia Rating (CDR) [20] by neurologists with formal CDR training when staging is clinically indicated, so its missingness (46.3%; Table 1) reflects clinical indication rather than a random process.

In the third phase, on clinical indication according to Brazilian and international guidelines, selected participants undergo complementary investigation as part of their workup — amyloid PET (florbetaben), MRI, blood tests, cerebrospinal fluid (CSF) collection, formal neuropsychological evaluation or other tests.

### Additional dataset: Neuropsychological battery

Patients with a clinical indication for neuropsychological assessment undergo a structured protocol applied by a trained neuropsychologist; as of October 2026, 176 participants (32.2%) had completed the core battery (Table 1). The protocol comprises this core battery plus expanded modules added by clinical question, focusing on language, visuospatial and praxis function, executive function and social cognition.

The core battery samples the main cognitive domains: episodic memory (RAVLT [21]; CERAD figure recall [22]); attention and processing speed (forward Digit Span [23]; Trail Making Test part A [24]; Stroop Test parts A and B [25]); executive function (Trail Making Test part B; Five Digit Test [26]; backward Digit Span; Stroop Test part C; Clock Drawing Test [27]); language (phonemic and semantic verbal fluency [28]); and visuospatial and praxis function (Clock Drawing Test; CERAD figure cop; Trail Making Test part A).

### Additional dataset: Imaging repository

All neuroimaging acquired for clinical diagnosis — structural MRI (n = 248), FDG-PET (n = 12) and florbetaben amyloid PET (n = 130) — is archived for later research use under the broad consent, which explicitly covers clinical images, with access restricted to designated study delegates. Images are converted from DICOM to NIfTI at archiving, with quality checked at acquisition.

### Additional dataset: Biofluid repository

Biological sampling is designed around the patient’s clinical pathway: whenever a participant is already scheduled for a clinical blood draw, a single venepuncture obtains both the requested tests and aliquots for the biorepository, following the TRIAD cohort’s model (Translational Biomarkers in Aging and Dementia, McGill University) [29]. Blood is processed within 15 minutes under a written standard operating procedure and stored as plasma, buffy coat (DNA), serum and whole blood in up to 20 aliquots of 1 mL at −80 °C.

Blood banking is offered to all consenting participants; as of October 2026, 126 of 547 (23%) had a banked sample, reflecting participants without a scheduled clinical draw yet and a minority (about 5%) who declined. In the 12 participants undergoing a clinically indicated lumbar puncture, residual CSF is aliquoted and banked when volume allows. Because clinical biomarkers (CSF, PET, plasma) are obtained on indication rather than at random, this profile reports no biomarker accuracy or prevalence, presenting the biorepository as infrastructure for future systematic assays.

### Data dictionary and harmonisation

All variables are captured through a structured case-report form governed by a predefined data dictionary. With no national common-data-element standard for cognitive disorders in Brazil, the dictionary is designed to be shareable and to anchor harmonisation across other secondary-care centres. For interoperability it follows version 3 of the NACC Uniform Data Set (NACC UDS v3) [30], with demographics, health history and the CDR adopted directly and the cognitive and neuropsychological modules adapted to the Brazilian instruments above.

### Data quality and completeness

Data quality is supported by a single structured form and by training all staff who administer the baseline screening procedures. The PI performs monthly quality control — a consistency check across the clinical record, screening database and imaging and biorepository logs, and a count of missing values per variable with reasons. Missingness is concentrated in the CDR, rated on clinical indication, and the pre-April-2026 QDRS (Table 1).

### Patient and public involvement

Patients and the public were not involved in the design, conduct or reporting of PORTO-AD; the cohort was conceived by the clinical team as part of routine care. Participants receive their own clinical results as part of care, and dissemination of cohort findings to participants and the public is planned through the Memory Center and the hospital’s communication channels.

## FINDINGS TO DATE

Because PORTO-AD is reported at baseline, its principal finding to date is a description of who reaches private secondary cognitive care in this setting (Table 1). Participants had a mean age of 70.7 years (SD 11.3), were predominantly women (66%), highly educated, and of self-reported White ancestry. The syndromic spectrum was dominated by mild cognitive impairment (38.5%), amnestic dementia (31.5%), and subjective cognitive decline (13%); a frequent cardiovascular profile (hypertension 48%, hyperlipidaemia 52%) was also evident.

The platform has already produced a proof-of-concept methodological output: using cohort data, the Brazilian-Portuguese QDRS was validated, establishing its diagnostic properties and cut-off values in this population (published 2026) [15]. The QDRS entered routine screening in April 2026 and has since been completed by nearly every newly enrolled participant (148 of 152). This shows that a locally validated instrument can be produced from data gathered at no additional cost during routine secondary care — evidence that the care-embedded model yields research-grade output.

## FUTURE PLANS

The value of PORTO-AD lies in what a self-sustained, care-embedded, harmonisable cohort makes possible, anchored in infrastructure that already exists. The cohort is positioned to validate and locally calibrate cognitive, functional and staging instruments in Brazilian Portuguese, including in a highly educated stratum where education-specific cut-offs matter. Its biorepository of blood and CSF and archived neuroimaging enable systematic biomarker studies — for example plasma p-tau217 — including their validation and calibration in Brazilian patients. The current sample is, however, predominantly White and highly educated; calibration in admixed, low-education populations will require harmonisation with centres serving the public system.

PORTO-AD also enables investigation of the interplay among vascular risk factors, cerebrovascular disease and neurodegenerative processes; longitudinal evidence from cognitively unimpaired older adults indicates that late-life hypertension and amyloid-β pathology interact in association with subsequent memory decline [31]. Combining longitudinal cognition with vascular risk profiles, neuroimaging and biological samples may clarify how vascular health contributes to cognitive decline and identify modifiable factors shaping cognitive trajectories, informing brain-health and dementia-prevention strategies in LMICs.

Because sampling is consecutive, the cohort provides real-world data on who reaches specialist cognitive care in the private secondary-care sector — the diagnostic mix, presenting complaints and severity — a level rarely characterised in middle-income countries, and supports characterising presentations underrepresented in tertiary cohorts, including mixed vascular contributions and atypical or early-onset cases. Structured data, biomarkers and banked samples yield a trial-ready population for an underrepresented region, and the workflow is a replicable model of research-generating secondary care whose value will grow as the waves accrue. We present PORTO-AD as an open platform and welcome collaboration.

## STRENGTHS AND LIMITATIONS

PORTO-AD is designed to be self-sustaining, generating a research-grade cohort from routine secondary care without a dedicated research grant. Its principal strength is the sampling frame: consecutive enrolment of everyone referred removes volunteer selection and describes the patients who actually reach specialist care at this level, at no additional cost to them. The single-venepuncture biorepository of blood and CSF, archived clinical neuroimaging, adjudicated diagnoses, the in-cohort QDRS validation and fellow-led follow-up are further strengths, and the data dictionary, based on NACC UDS v3, is designed for harmonisation with other centres.

Several limitations should be read alongside these strengths. First, the cohort is selected by the health system the cohort is based on - the service is private-pay, so the baseline sample is highly educated and 95% self-reported White. PORTO-AD therefore does not yet address the gap in cohorts of admixed, low-education Latin American populations; it characterises the private secondary-care stratum, and generalisation to the public system or wider population requires caution. Second, it is not population-based: entry is conditional on referral, so all frequencies are conditional on reaching the service, not population prevalences. Third, the model is not entirely cost-free: the hospital funds sample processing and storage, the fellowship is an unpaid training post, and complementary investigations (PET, MRI, CSF) are financed as clinical care, so their coverage reflects clinical indication and ability to pay; replication elsewhere, including the public system (SUS) via PROADI-SUS, would require funding for biobanking and coordination. Finally, some baseline variables carry substantial missingness: the CDR (46%), rated on clinical indication, and the QDRS (66%), introduced into routine screening in April 2026.

## COLLABORATION AND DATA ACCESS

Individual-level data and biological samples are not openly available, because the terms of consent and Brazilian data-protection law (LGPD) do not permit open deposition of identifiable clinical data. All participants provide broad informed consent for the future research use of their clinical data, archived images and banked samples, under a form approved by the Research Ethics Committee (CEP) of Hospital Moinhos de Vento (opinion 6.308.735; CAAE 73731323.7.0000.5330); the biorepository is registered with the same committee under CNS Resolution 441/2011. Access is governed by the principal investigator (WVB) as data custodian: requests with a brief proposal are e-mailed to the corresponding author and evaluated within 60 days; approved requests require ethics approval and a data- or material-transfer agreement, with data shared de-identified. Baseline data carry no access fee; sample retrieval, processing and shipment costs are borne by the requester. Enquiries and collaboration proposals are welcome.

## Ethics approval

This study, including the broad consent form and the research biorepository, was approved by the Research Ethics Committee (CEP) of Hospital Moinhos de Vento (opinion 6.308.735; CAAE 73731323.7.0000.5330). All participants provided written broad informed consent for the future research use of their clinical data, archived images and banked biological samples.

## Supporting information

STROBE checklist

## Data Availability

https://borellilab.org/cohort/

## Acknowledgements

We are grateful to all the patients who agreed to take part in PORTO-AD; this cohort exists because of them. We also thank the clinical and nursing teams, the research fellows and the wider staff of the Memory Center of Hospital Moinhos de Vento for making structured, care-embedded research possible.

## Contributors

WVB conceptualised and designed the study, conducted the formal analysis and wrote the manuscript. AB collected data, conceptualised the study and revised the manuscript. JES collected data, conceptualised the study and revised the manuscript. ALP collected the data and revised the manuscript. TMS, CHH, RK, MD and BJT collected the data. ERZ, PRN, LAN and SCOM conceptualised and designed the study and revised the manuscript. All authors reviewed and approved the final version of the manuscript and agree to be accountable for all aspects of the work. WVB is the guarantor.

## Use of artificial intelligence tools

A large language model (Claude, Anthropic) was used to assist with language editing and with the descriptive tabulation. The authors reviewed and verified all outputs and take full responsibility for the content of this manuscript; no AI tool is listed as an author.

## Patient consent for publication

Not required.

## Provenance and peer review

Not commissioned; externally peer reviewed.

## Data availability statement

Data are available upon reasonable request. Individual-level data and biological samples are not openly available because the terms of consent and Brazilian data-protection law (LGPD) do not permit open deposition of identifiable clinical data. De-identified data and samples are available to researchers on request to the corresponding author (WVB), subject to approval by the Research Ethics Committee of Hospital Moinhos de Vento and a data- or material-transfer agreement. The analysis code used to produce the baseline tables and figures is available from the corresponding author.

