## Supplementary material for "Cohort profile: the Porto Alegre Longitudinal Study of Aging and Neurodegenerative Diseases (PORTO-AD), a self-sustained research cohort in memory care, southern Brazil"

### Supplementary Table S1. Overlap of additional datasets among the 547 participants in the cohort.

| **Combination of datasets** | **n** | **% (of 547)** |
| --- | --- | --- |
| None of the four | 234 | 42.8 |
| MRI | 69 | 12.6 |
| Neuropsychology + MRI | 65 | 11.9 |
| Neuropsychology + MRI + Amyloid PET | 58 | 10.6 |
| MRI + Amyloid PET | 49 | 9.0 |
| Neuropsychology | 40 | 7.3 |
| Amyloid PET | 11 | 2.0 |
| Neuropsychology + Amyloid PET | 9 | 1.6 |
| CSF | 5 | 0.9 |
| Neuropsychology + MRI + CSF | 3 | 0.5 |
| MRI + Amyloid PET + CSF | 2 | 0.4 |
| MRI + CSF | 1 | 0.2 |
| Neuropsychology + MRI + Amyloid PET + CSF | 1 | 0.2 |

Datasets: neuropsychological core battery (n = 176), MRI (n = 248), amyloid PET (n = 130), CSF (n = 12). Pairwise overlaps: neuropsychology–MRI 127; neuropsychology–PET 68; neuropsychology–CSF 4; MRI–PET 110; MRI–CSF 7; PET–CSF 3. Participants with ≥1 dataset: 313 (57.2%); ≥2: 188 (34.4%); ≥3: 64 (11.7%); all four: 1 (0.2%).

**Supplementary Figure 1.** Overlap of additional datasets in the cohort. (A) Upset plot of exclusive combinations of neuropsychological core battery (n = 176), MRI (n = 248), amyloid PET (n = 130) and CSF (n = 12); bars are coloured by the number of datasets in each combination, and participants with none of the four (n = 234, 42.8%) are omitted from the intersections. (B) Number of additional datasets per participant. Datasets reflect clinically indicated investigations recorded in the Center’s log, not research protocol allocation.

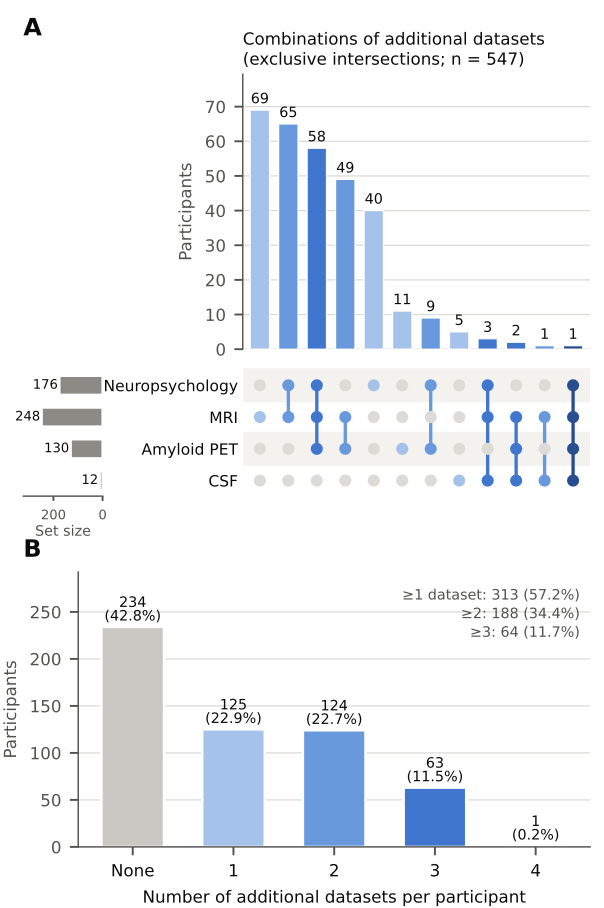
