## Supplementary material for "Cohort profile: the Porto Alegre Longitudinal Study of Aging and Neurodegenerative Diseases (PORTO-AD), a self-sustained research cohort in memory care, southern Brazil": STROBE checklist

**STROBE Statement — Checklist of items that should be included in reports of cohort studies**

| **Section/Topic** | **Item No** | **Recommendation** | **Reported in (section of manuscript)** |
| --- | --- | --- | --- |
| **Title and abstract** | 1 | (a) Indicate the study's design with a commonly used term in the title or the abstract. (b) Provide in the abstract an informative and balanced summary of what was done and what was found. | Title ("Cohort profile"); Abstract (Purpose, Participants, Findings to date, Future plans) |
| **Background/rationale** | 2 | Explain the scientific background and rationale for the investigation being reported. | Introduction, paragraphs 1–3 |
| **Objectives** | 3 | State specific objectives, including any prespecified hypotheses. | Introduction, final paragraph |
| **Study design** | 4 | Present key elements of study design early in the paper. | Abstract; Cohort description – Setting and participants |
| **Setting** | 5 | Describe the setting, locations, and relevant dates, including periods of recruitment, exposure, follow-up, and data collection. | Cohort description – Setting and participants (October 2023 – 28 October 2026); Follow-up |
| **Participants** | 6 | (a) Give the eligibility criteria, and the sources and methods of selection of participants. Describe methods of follow-up. (b) For matched studies, give matching criteria and number of exposed and unexposed. | Cohort description – Setting and participants; Follow-up. (b) Not applicable |
| **Variables** | 7 | Clearly define all outcomes, exposures, predictors, potential confounders, and effect modifiers. Give diagnostic criteria, if applicable. | Measures – Core clinical and cognitive assessment; Additional datasets; Data dictionary and harmonisation |
| **Data sources/measurement** | 8 | For each variable of interest, give sources of data and details of methods of assessment (measurement). Describe comparability of assessment methods if there is more than one group. | Measures (all subsections); Table 1 |
| **Bias** | 9 | Describe any efforts to address potential sources of bias. | Cohort description – Setting and participants (consecutive sampling); Data quality and completeness; Strengths and limitations |
| **Study size** | 10 | Explain how the study size was arrived at. | Cohort description – Setting and participants (all consecutive patients; 571 assessed, 547 included) |
| **Quantitative variables** | 11 | Explain how quantitative variables were handled in the analyses. If applicable, describe which groupings were chosen and why. | Measures – Core clinical and cognitive assessment (raw scores; education recorded separately); Table 1 footnote |
| **Statistical methods** | 12 | (a) Describe all statistical methods, including those used to control for confounding. (b) Describe any methods used to examine subgroups and interactions. (c) Explain how missing data were addressed. (d) If applicable, explain how loss to follow-up was addressed. (e) Describe any sensitivity analyses. | (a) Descriptive statistics only (Table 1: mean/SD, median/IQR, n/%). (b) Not applicable. (c) Missing values reported per variable (Table 1; Data quality and completeness). (d) Follow-up not yet completed (Follow-up). (e) Not applicable |
| **Participants** | 13 | (a) Report numbers of individuals at each stage of study. (b) Give reasons for non-participation at each stage. (c) Consider use of a flow diagram. | Cohort description – Setting and participants (571 assessed; 18 without consent; 6 without baseline record; 547 included; 440 broad consent); Figure 1 |
| **Descriptive data** | 14 | (a) Give characteristics of study participants and information on exposures and potential confounders. (b) Indicate number of participants with missing data for each variable of interest. (c) Summarise follow-up time. | Table 1; Findings to date; Follow-up (encounters, return visits) |
| **Outcome data** | 15 | Report numbers of outcome events or summary measures over time. | Not applicable at baseline; Table 1 (syndromic diagnosis, CDR); Follow-up |
| **Main results** | 16 | (a) Give unadjusted estimates and, if applicable, confounder-adjusted estimates and their precision. (b) Report category boundaries when continuous variables were categorised. (c) If relevant, consider translating estimates of relative risk into absolute risk. | Not applicable (descriptive cohort profile); Table 1 |
| **Other analyses** | 17 | Report other analyses done—e.g. analyses of subgroups and interactions, and sensitivity analyses. | Online supplemental table S2 and figure S1 (overlap of additional datasets) |
| **Key results** | 18 | Summarise key results with reference to study objectives. | Findings to date |
| **Limitations** | 19 | Discuss limitations of the study, taking into account sources of potential bias or imprecision. Discuss both direction and magnitude of any potential bias. | Strengths and limitations; Strengths and limitations of this study box |
| **Interpretation** | 20 | Give a cautious overall interpretation of results considering objectives, limitations, multiplicity of analyses, results from similar studies, and other relevant evidence. | Findings to date; Future plans |
| **Generalisability** | 21 | Discuss the generalisability (external validity) of the study results. | Strengths and limitations (private-pay, single-site; conditional on referral) |
| **Funding** | 22 | Give the source of funding and the role of the funders for the present study and, if applicable, for the original study on which the present article is based. | Funding statement |
